# Stroke risk in pregnancy and the postpartum period: a national population-based cohort study from the COVID-19 pandemic

**DOI:** 10.64898/2026.12.21.26371097

**Authors:** Jasmine X Kiley, Isabel Walter, Alexia Sampri, Lars Murdock, Manuel Martellini O Nocentini, Luigi Filippo Brizzi, Thomas Bolton, John Nolan, Fionna Chalmers, Catriona Bhagra, Jennifer E Jardine, William Whiteley, Angela M Wood, Elena Raffetti, Catherine E Aiken, the CVD-COVID-UK/COVID-IMPACT Consortium

## Abstract

**Background:** The risk of stroke is elevated throughout pregnancy and the first year postpartum. COVID-19 infection also carries a strong association with stroke relative to other viral infections. Whether COVID-19 infection or vaccination alters population-level stroke risk during pregnancy or the postpartum phase is not understood. We aimed to characterise the intersection between pregnancy, stroke risk, and COVID-19 infection.

**Methods and Findings:** In this retrospective, whole-population cohort study using twelve linked electronic health record datasets from the NHS England Secure Data Environment, we included women aged 16-55 years in England with a recorded delivery between 1 November 2019 and 30 June 2024. We estimated stroke incidence across gestational and postpartum intervals, and associations with in-pregnancy COVID-19 infection, COVID-19 vaccination, pregnancy complications, and, where applicable, time since previous stroke.

Compared with the six months before pregnancy, incidence approximately doubled during the third trimester (IRR 1.97, 95% CI 1.58-2.45) and peaked in the first 6 weeks postpartum (4.70, 3.79-5.83). In-pregnancy COVID-19 was not associated with in-pregnancy stroke (aHR 1.41, 0.89-2.23) or postpartum stroke (1.20, 0.87-1.65), and COVID-19 vaccination was not associated with in-pregnancy stroke (1.05, 0.74-1.49). Pre-eclampsia was associated with in-pregnancy stroke (aHR 7.28, 3.01-17.60), whereas gestational diabetes was not. Among 1,935 women with prior stroke, recurrence risk fell with each additional year since the index stroke (aHR 0.944, 0.923-0.966).

Limitations included reliance on routine clinical coding, which may have under- or overestimated stroke episodes, potential residual confounding in the vaccination analysis, and curation of the pregnancy cohort from recorded births, thus not capturing early losses and terminations.

**Conclusions:** Stroke in pregnancy and postpartum were rare but most likely around the time of delivery. Stroke in pregnancy was strongly associated with shorter time since prior stroke and hypertensive disorders of pregnancy rather than COVID-19 infection or vaccination status. These findings support risk-stratified preconception counselling and enhanced perinatal monitoring for women with previous stroke contemplating pregnancy.

## Introduction

The risk of stroke is elevated throughout pregnancy and the postpartum period.^1,2^ In the 2026 MBRRACE-UK report,^3^ stroke once again appears among the leading causes of maternal death in the UK. The report suggests that improvements to care are necessary to reduce the number of women who die of stroke during pregnancy. The COVID-19 pandemic introduced a further complicating factor, with evidence suggesting that COVID-19 infection during pregnancy may increase the relative risk of severe maternal and perinatal complications.^4–6^ COVID-19 may be a driver of cerebrovascular events (CVE), including stroke, as COVID-19 infection carries a strong association with thromboembolic risk relative to other viral infections.^7^

Taken together, the combination of pregnancy and COVID-19 infection may pose particularly high risk for stroke in women of reproductive age. Despite this, investigation of vascular risk in pregnant women with COVID-19 has been limited to small outpatient cohorts,^8^ with population-level risk as yet unexplored. Furthermore, while stroke recurrence rates during pregnancy and postpartum have been explored, they remain under-characterised at the population level,^9,10^ leaving gaps in guidelines for the pregnancy and pre-conception care of women of reproductive age who have previously experienced stroke.^11^

Optimal preventive management for recurrent stroke during pregnancy and post-partum also remains uncertain. During the COVID-19 pandemic, individuals with prior stroke history were prioritised for early COVID-19 vaccine access because of their increased risk of adverse outcomes.^12,13^ However, while the COVID-19 vaccine has since been shown to be safe in pregnancy,^14^ some women were hesitant to receive it.^15^ Measurement of stroke care quality has been previously observed during the COVID-19 pandemic, but without a focus on pregnancy.^16^ Along with early access to preventive interventions, individuals who are at risk for stroke are often prescribed a combination of antiplatelets, anticoagulants, and antihypertensive medication,^17^ but medical management of this high risk population in pregnancy has not been well described.

To address these research gaps, we used electronic health records (EHR) from England to examine in-pregnancy and postpartum stroke risk with respect to COVID-19 infection, vaccination uptake, and medication dispensing among pregnant women aged 16-55 years with a recorded delivery during and immediately following the COVID-19 pandemic.

We aimed to describe rates of stroke and recurrent stroke during pregnancy and post-partum at the national level, including how COVID-19 and other factors may influence the risk of pregnancy-related stroke. This will allow us to identify opportunities to optimise management and inform future guidelines for care of individuals with stroke risk, including those with prior stroke and pregnancy complications, both during and after pregnancy.

## Methods

### Study Design and Population

We conducted a retrospective cohort study using twelve linked EHR datasets with whole-population coverage from the NHS England Secure Data Environment, accessed via the British Heart Foundation Data Science Centre’s CVD-COVID-UK/COVID-IMPACT Consortium (Supplemental Table 1). We included all women in England aged 16-55 with a recorded delivery date between 1 November 2019 and 30 June 2024. This study was reported in accordance with the STROBE guidelines cohort checklist (Supplemental Table 2).

### Identifying Stroke Episodes

Our primary outcome was stroke (in-pregnancy or up to 1 year postpartum). Stroke was identified from primary care (GDPPR), secondary care (HES-APC), and death records (Office for National Statistics (ONS)), with validation against the Sentinel Stroke National Audit Programme (SSNAP). The lookback period for each woman included all records since her own date of birth. Stroke was categorised into subtypes of ischaemic stroke (IS), intracerebral haemorrhage (ICH), subarachnoid haemorrhage (SAH), and not otherwise specified (NOS). Subdural haemorrhage (SDH), transient ischaemic attack (TIA), and cerebral venous thrombosis (CVT) were included for sensitivity analysis of cerebrovascular events more broadly (Supplemental Table 3). Codelists were assembled using OpenCodelists (from OpenSAFELY^18^) and expert clinical consensus (checked by two clinicians (IW, LFB) and reviewed by a stroke specialist (WW)). Further details are provided in the Supplement.

### Exposures and Covariates of Interest

Exposures included COVID-19 diagnosis in pregnancy, COVID-19 vaccination before or during pregnancy, stroke medication dispensing, pregnancy complications (gestational diabetes, gestational hypertension, eclampsia/preeclampsia/HELLP, and baby born small-for-gestational age; Supplemental Table 4), and where applicable, most recent stroke prior to pregnancy (index stroke). Stroke was identified as occurring within three timeframes: pre-pregnancy (most recent stroke prior to conception, exposure), in-pregnancy (conception to delivery, outcome), and postpartum (delivery+1 day to 1 year after delivery, outcome). In-pregnancy and postpartum stroke were deemed “pregnancy-related stroke”. Covariates of interest included maternal age, ethnic group, deprivation status, region of England, smoking status, history of hypertension, history of diabetes, history of depression, history of high pre-/early-pregnancy BMI (up to 4 months gestation, ≥25 kg/m^2^), history of other medical condition, history of previous pregnancy, multiple gestation, mode of delivery, and time since index stroke (Supplemental Table 5).

### Statistical Analysis

All analyses were performed using Python and R statistical software (v4.0.3), with statistical significance set at a two-tailed *p*-value of 0.05.

### Descriptive Analysis

Baseline characteristics of the study sample were summarised. Continuous variables (e.g. maternal age) were reported as means with standard deviations or medians with interquartile ranges according to their distribution, and categorical variables as counts with percentages.

### Case-Cohort Design

Given the size of the pregnancy cohort relative to the small number of strokes, we adopted a case-cohort framework in which a random 5% subcohort was drawn (fixed seed=42) and combined with all cases of each endpoint for computational efficiency. For time-fixed exposures, hazard ratios were estimated using case-cohort Cox models with Lin-Ying weighting. For time-varying exposures, we fitted weighted Cox models incorporating the case-cohort sampling weights. All Cox models were adjusted for maternal age, ethnicity, deprivation quintile, region of England, medical history, smoking status, multiple gestation, and history of previous pregnancy unless otherwise specified. Postpartum models included adjustment for mode of delivery. Incidence rates, person-time, and descriptive characteristics were derived from the full cohort.

### Stroke Incidence and Risk

Incidence rates for in-pregnancy and postpartum stroke were calculated as events per 100,000 person-years with 95% confidence intervals, with person-time accruing from conception to delivery (in-pregnancy) and from delivery to one year postpartum. The association between in-pregnancy COVID-19 diagnosis and stroke episode was estimated using a time-varying Cox model for in-pregnancy stroke (COVID-19 entered as a time-updated exposure) and a fixed-baseline case-cohort Cox model for postpartum stroke. Variation in risk across gestational and postpartum intervals (first, second, and third trimesters; 0-6, 7-12, and 13-52 weeks postpartum) was quantified using segmented Poisson models to derive incidence rate ratios relative to the six months preceding pregnancy, and weekly stroke rates were calculated to plot an absolute hazard curve. Independent predictors of stroke were identified with multivariable Cox models, separated by stroke subtype.

### COVID-19 Vaccination Status Entering Pregnancy

Pre-pregnancy vaccination uptake was compared across (i) women with prior stroke, (ii) without prior stroke who went on to have a pregnancy-related stroke, and (iii) women with neither. Among pregnancies starting on or after 1 June 2021, full COVID-19 vaccination (two doses) before pregnancy start was modelled with logistic regression adjusted for maternal age, ethnicity, deprivation quintile, region of England and calendar month of pregnancy start. Additionally, COVID-19 vaccination before or during pregnancy was analysed as a time-updated exposure among pregnancies starting on or after 1 June 2021. Women contributed person-time as not fully vaccinated from conception until the date of their second dose, and as fully vaccinated thereafter. Secondary models split exposure by the timing of the second dose (before versus during pregnancy), by time-updated dose state (unvaccinated, 1 dose, 2+ doses), and by number of doses (0-3). Case-cohort Cox models were fitted with inverse-probability-of-sampling weights and robust standard errors, and were adjusted for the main covariate set plus COVID-19 infection before pregnancy and calendar month of conception. Stroke-free probability by time-updated vaccination status was displayed with Simon-Makuch curves.

### Pregnancy complications

Adjusted hazard ratios (baseline covariates, plus delivery mode for postpartum models) for pregnancy complications (pre-eclampsia/eclampsia/HELLP, gestational hypertension, gestational diabetes, small-for-gestational age, and COVID-19 diagnosis) were estimated with each complication entered simultaneously and mutually adjusted. In-pregnancy complications were modelled as time-varying, switching on at diagnosis date. In postpartum models, pre-eclampsia and gestational hypertension were time-varying while gestational diabetes, small-for-gestational age, and COVID-19 were fixed baseline.

### Recurrent stroke and medication

Within the sub-cohort entering pregnancy with prior stroke, recurrence incidence rates were calculated overall and by time since index stroke. The association between time since index stroke and the first in-pregnancy or postpartum recurrent stroke was estimated with a Cox model, with follow-up from conception, adjusted for the main covariate set. The effect of secondary-prevention medication on recurrence was assessed using inverse probability of treatment weighting (IPTW) Kaplan-Meier curves. Both medication comparisons (preconception treatment vs. no preconception treatment, continuation in pregnancy vs. discontinuation) were complete-case for the propensity-score covariates. The propensity score was estimated by logistic regression including maternal age, history of hypertensive disease, and time since index stroke (<1 year, 1-5 years, 5+ years (pre-specified)). Stabilised inverse-probability-of-treatment weights were truncated at the 1st and 99th percentiles. Balance was assessed with standardised mean differences (threshold 0.10). 95% CIs for the weighted Kaplan-Meier curves and the day-280 risk difference were obtained by non-parametric percentile bootstrap (200 replicates). Crude Kaplan-Meier curves, log-rank tests and crude cumulative incidence at day 280 were calculated in addition to the weighted estimates. A covariate-adjusted Cox model (exposure, maternal age, history of hypertensive disease, and time-since-index-stroke) was fitted.

### Sensitivity analysis

To check the stability of our results in women who had experienced cerebrovascular events generally, all primary analyses were repeated following episode curation including admissions not involving an overnight stay and clinical codes for CVT, SDH, and TIA.

### Ethical approvals

The North East - Newcastle and North Tyneside 2 research ethics committee provided ethical approval for the CVD-COVID-UK/COVID-IMPACT research programme (REC No 20/NE/0161) to access, within secure trusted research environments, unconsented, whole-population, anonymised data from electronic health records collected as part of patients’ routine healthcare. In line with NHS England’s data anonymisation requirements, analyses were conducted on exact individual-level data, but all reported counts are rounded to the nearest five and counts less than ten were set to ‘<10’ to protect patient confidentiality.

## Results

The pregnancy cohort comprised 2,022,570 pregnancies, within which the stroke sub-cohort numbered n=2,630 (Supplemental Tables 6-8). 340 women had an in-pregnancy stroke and 550 had a postpartum stroke, of whom 50 women had a stroke in both timeframes. There were 1,935 women with a pre-pregnancy stroke history. 85 had a recurrent in-pregnancy stroke and 80 had a recurrent postpartum stroke, of whom 20 had a recurrent stroke in both timeframes.

### Stroke Risk in Pregnancy and Postpartum

1 in 5,931 pregnant women in England experienced a stroke during pregnancy, with a further 1 in 3,677 experiencing stroke in the year after birth (Supplemental Table 9). In total, 1 in 2,408 women experienced a stroke in pregnancy or post-birth. An in-pregnancy COVID-19 diagnosis was not associated with in-pregnancy stroke (aHR 1.41, 95% CI 0.89-2.23, p=0.14) or postpartum stroke (aHR 1.20, 95% CI 0.87-1.65, p=0.26).

Compared with the six months before pregnancy, stroke incidence was not raised in the first (IRR 1.18, 95% CI 0.91-1.54) or second trimester (1.06, 0.82-1.37), but approximately doubled in the third trimester (1.97, 1.58-2.45) (Figure 1). Risk peaked in the first six weeks after delivery (4.70, 3.79-5.83) and remained elevated in the first year postpartum. This was also reflected in calculation of absolute weekly hazard (Supplemental Figure 1).

**Figure 1.**
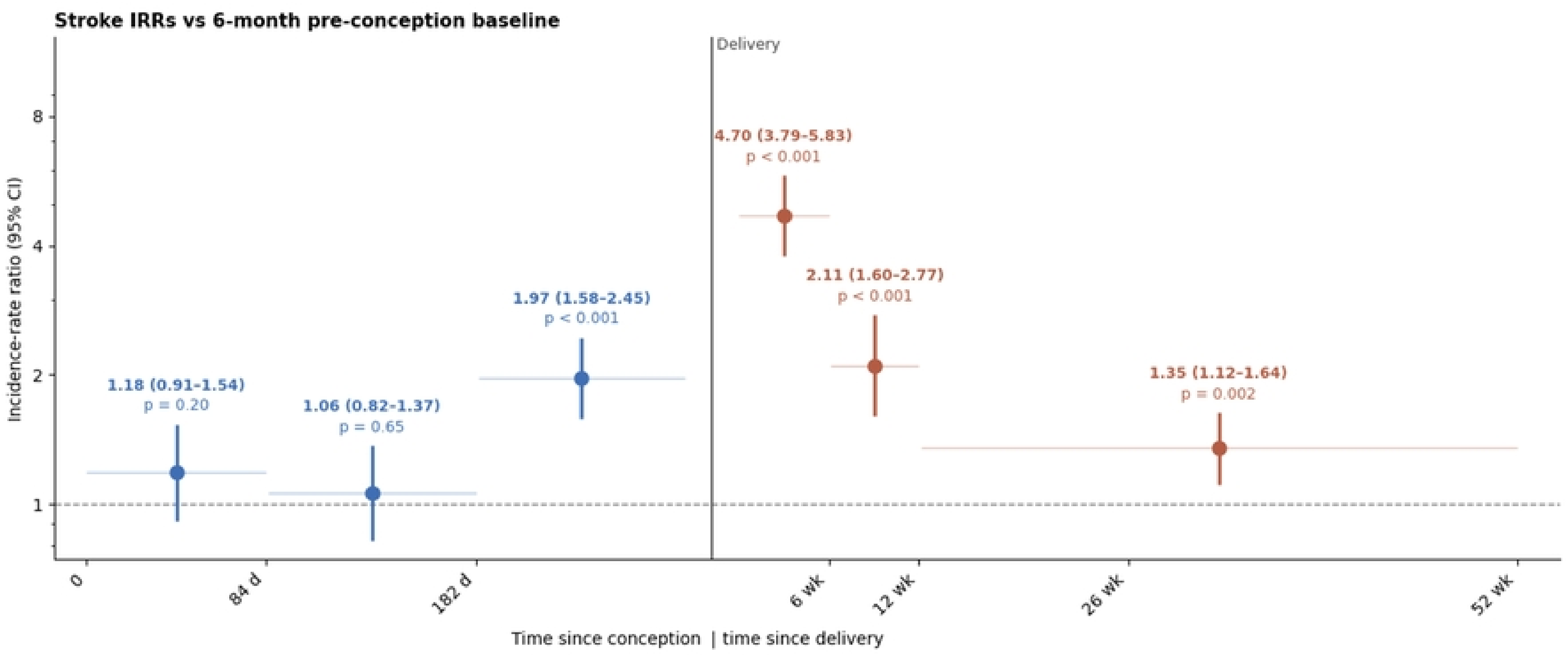
Incidence rate ratios of stroke in pregnancy and postpartum versus the six months prior to pregnancy. Defined risk periods are pre-specified. The reference period was the 182 days before conception.

Associated risk factors for stroke showed similar patterns in-pregnancy and postpartum (Figure 2, Supplemental Table 10). History of hypertension was a consistent signal overall and across most subtypes in both in-pregnancy and postpartum (Supplemental Tables 11&12).

**Figure 2.**
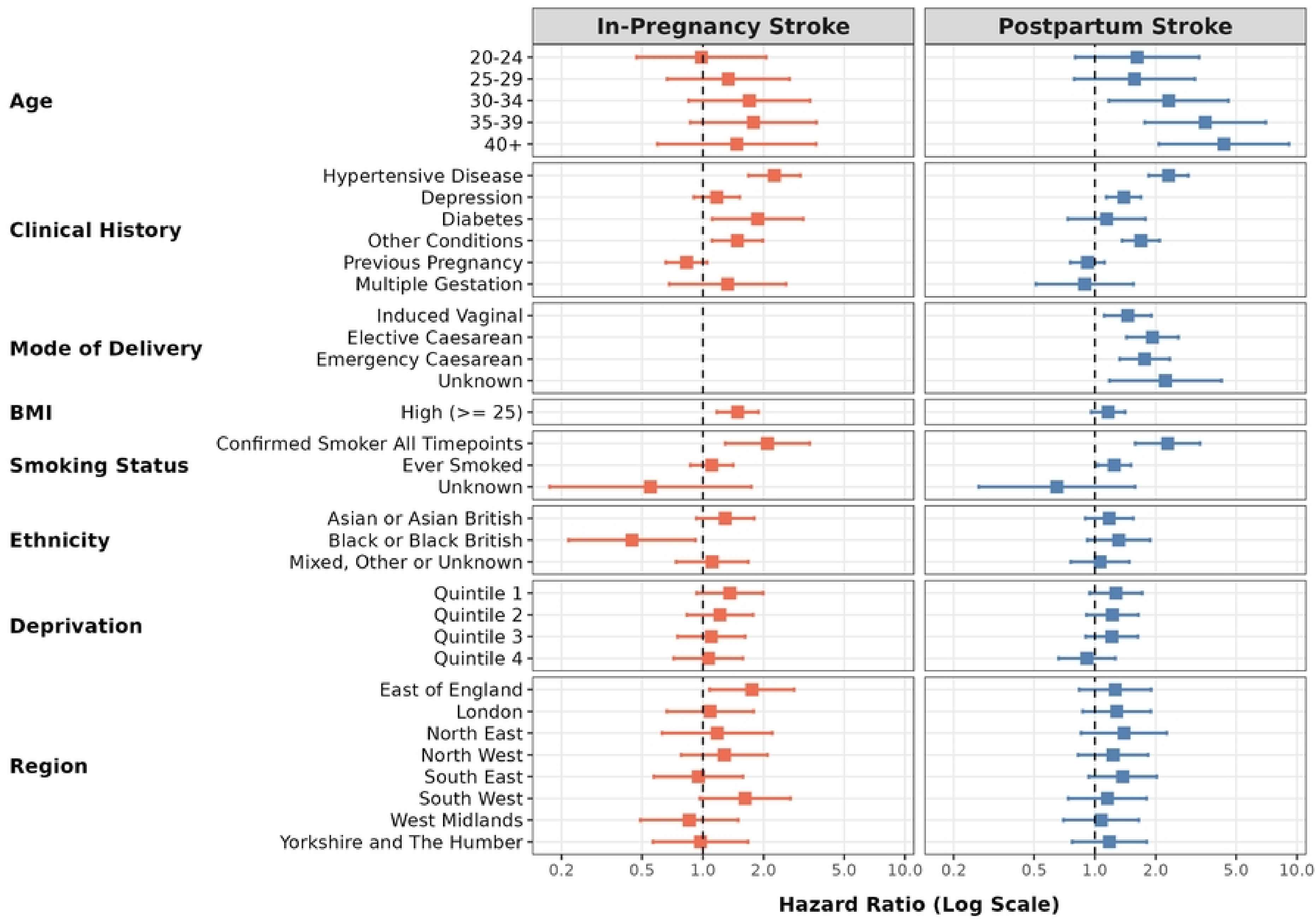
Adjusted hazard ratios for independent predictors of stroke, in-pregnancy (A) and postpartum (B). References: Age = <20; Ethnicity = White; Deprivation = Quintile 5 (least deprived); Region = East Midlands; Smoking = Never Smoked; Delivery mode = Spontaneous Vaginal.

### COVID-19 Vaccination Status Entering Pregnancy

Among pregnancies starting on or after 1 June 2021, 72% of women with a prior stroke had received two vaccine doses before pregnancy, compared with 63% of women with no stroke history who went on to have a pregnancy-related stroke and 63% of women with neither. In the adjusted model, women with prior stroke history were more likely to have been fully vaccinated before pregnancy than women with no stroke history (aOR 1.28, 95% CI 1.09-1.50, p=0.002) (Figure 3A&C). By contrast, women with no prior stroke history who went on to experience a stroke in-pregnancy or postpartum had a similar chance of having been vaccinated as those who did not (aOR 1.01, 95% CI 0.79-1.31, p=0.91) (Figure 3B&C). Model-predicted uptake trajectories were approximately parallel across the study period.

**Figure 3.**
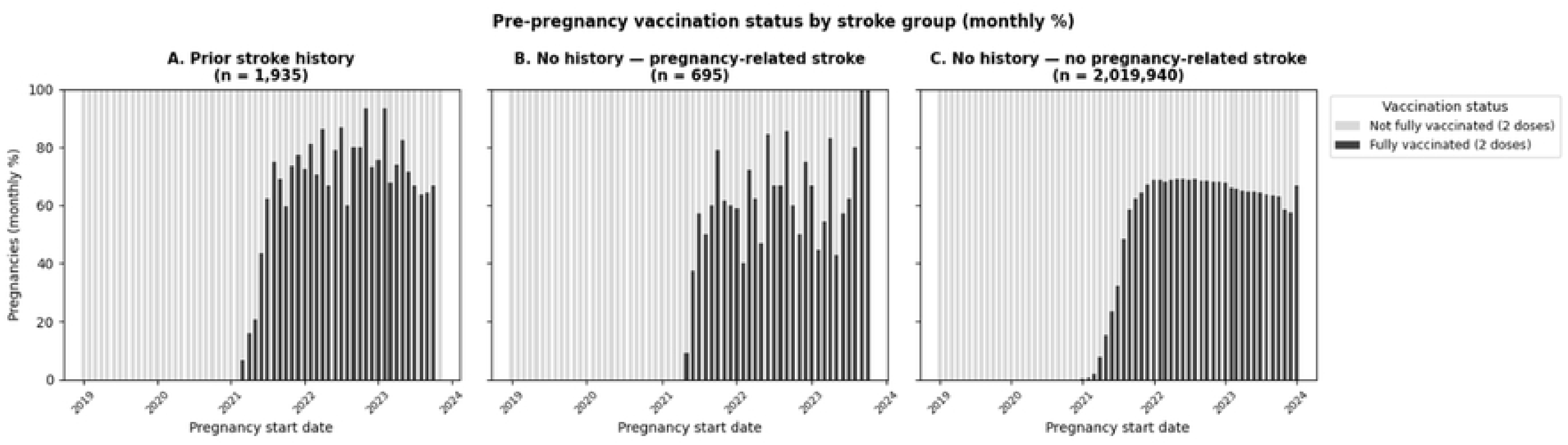
COVID-19 vaccination status of women entering pregnancy with (A) history of previous stroke (n=1,935), (B) no stroke history who would go on to have a stroke in-pregnancy or postpartum (n=695), and (C) no stroke history and no future in-pregnancy or postpartum stroke (n=2,019,940). Bars show the crude percentage of pregnancies, by month of pregnancy start, in which two vaccine doses had been received before pregnancy start (dark) or not (light), across the full study period. The adjusted comparison of uptake between groups was restricted to pregnancies starting on or after 1 June 2021.

### COVID-19 Vaccination Status and Stroke Risk

Among pregnancies starting on or after 1 June 2021, being fully vaccinated for COVID-19 was not associated with in-pregnancy stroke after adjustment (aHR 1.05, 95% CI 0.74-1.49, p=0.79; crude HR 1.21, 0.86-1.71, p=0.28) (Figure 4). Estimates were similar whether the second dose was received before (aHR 1.06, 0.74-1.52, p=0.73) or during pregnancy (aHR 0.86, 0.32-2.32, p=0.77), and there was no gradient by number of doses (Supplemental Tables 13-15, Supplemental Figure 2).

**Figure 4.**
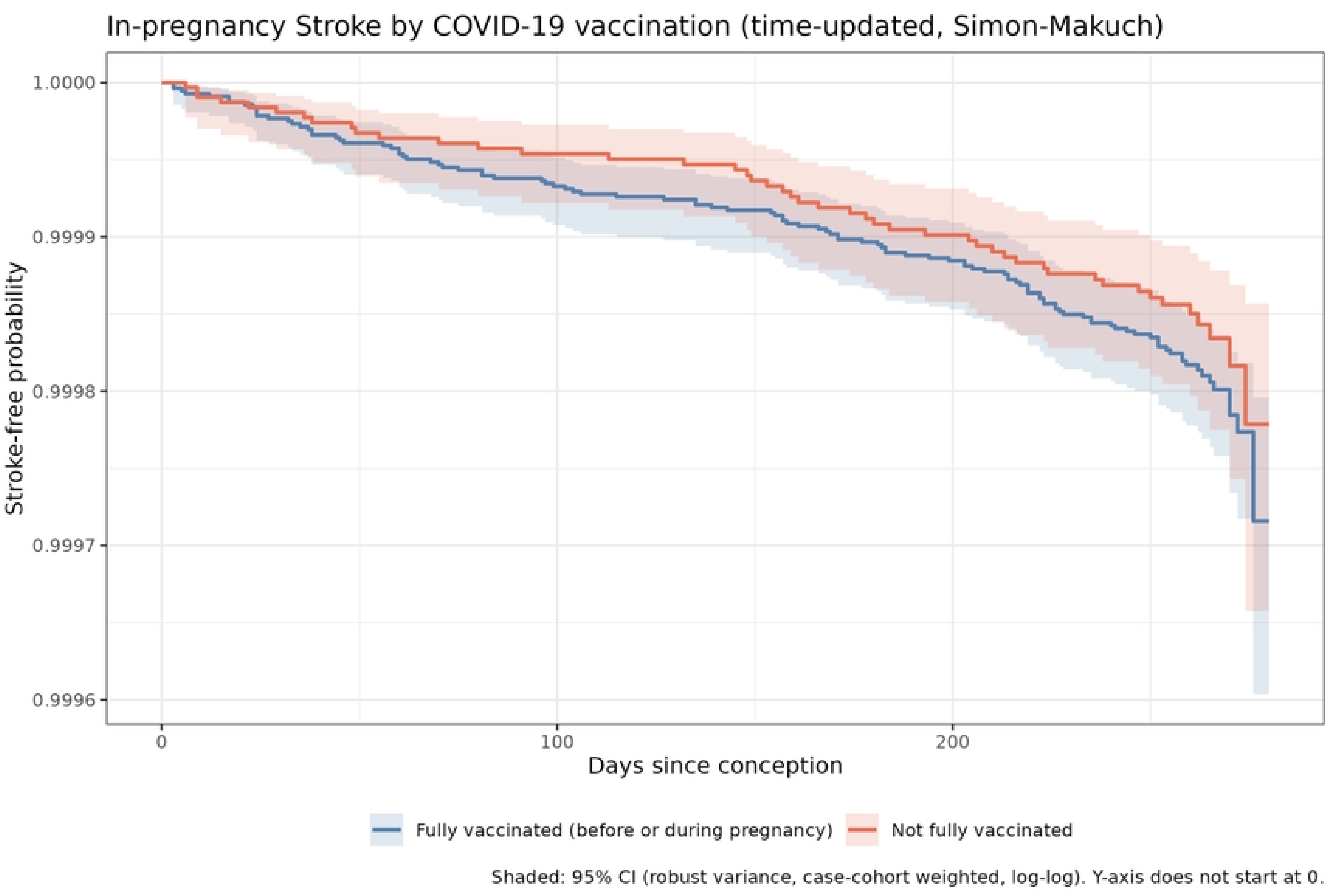
In-pregnancy stroke-free probability by COVID-19 vaccination status, treated as a time-updated exposure (Simon-Makuch). Pregnancies starting on or after 1 June 2021.

### Impact of Pregnancy Complications on Stroke Risk

Hypertensive disorders of pregnancy, especially pre-eclampsia, were associated with increased stroke risk, both during and after pregnancy (Table 1). Gestational diabetes and COVID-19 diagnosis in pregnancy were not associated with increased stroke risk, although baby born SGA was associated with elevated risk for postpartum stroke.

**Table 1.**
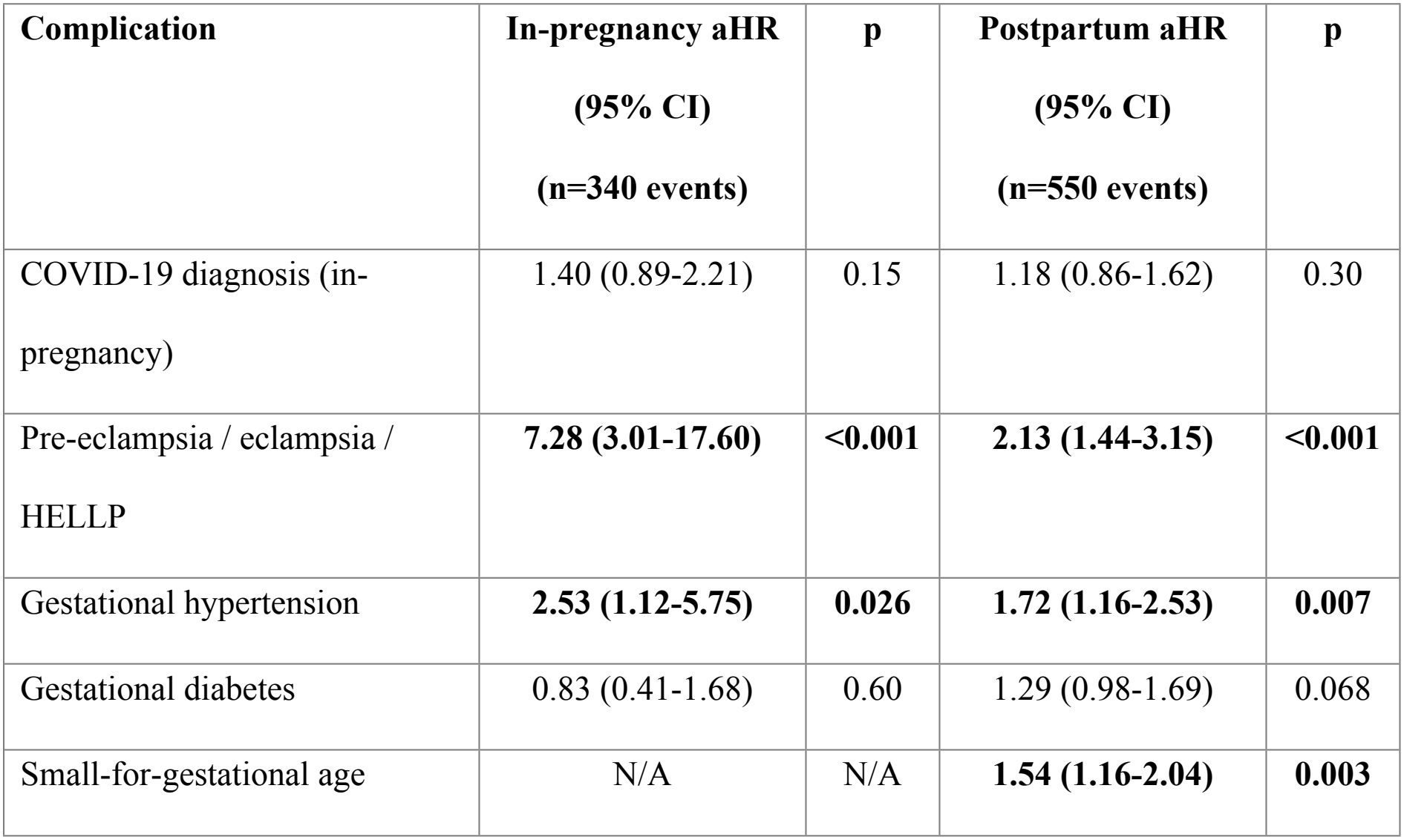
Impact of pregnancy complications on risk of in-pregnancy and postpartum stroke. Hazard ratios are mutually adjusted for the complications shown and for baseline covariates, plus mode of delivery for postpartum models. In-pregnancy complications and postpartum pre-eclampsia/gestational hypertension are time-varying. Bold indicates p<0.05.

| **Complication** | **In-pregnancy aHR<br>(95% CI)<br>(n=340 events)** | **p** | **Postpartum aHR<br>(95% CI)<br>(n=550 events)** | **p** |
|---|---|---|---|---|
| COVID-19 diagnosis (in-pregnancy) | 1.40 (0.89-2.21) | 0.15 | 1.18 (0.86-1.62) | 0.30 |
| Pre-eclampsia / eclampsia / HELLP | **7.28 (3.01-17.60)** | **<0.001** | **2.13 (1.44-3.15)** | **<0.001** |
| Gestational hypertension | **2.53 (1.12-5.75)** | **0.026** | **1.72 (1.16-2.53)** | **0.007** |
| Gestational diabetes | 0.83 (0.41-1.68) | 0.60 | 1.29 (0.98-1.69) | 0.068 |
| Small-for-gestational age | N/A | N/A | **1.54 (1.16-2.04)** | **0.003** |

### Recurrent Stroke in Pregnancy and Postpartum

We identified a sub-cohort of women entering pregnancy with a known pre-pregnancy stroke (n=1,935), 7.5% of whom (n=145/1935) had a further stroke during pregnancy or post-partum (Supplemental Table 16).

Each additional year between the index stroke and conception was associated with a ∼5.6% lower hazard of an in-pregnancy or postpartum recurrent stroke (aHR 0.944 per year, 95% CI 0.923-0.966, p<0.001) (Supplemental Table 17, Figure 5).

**Figure 5.**
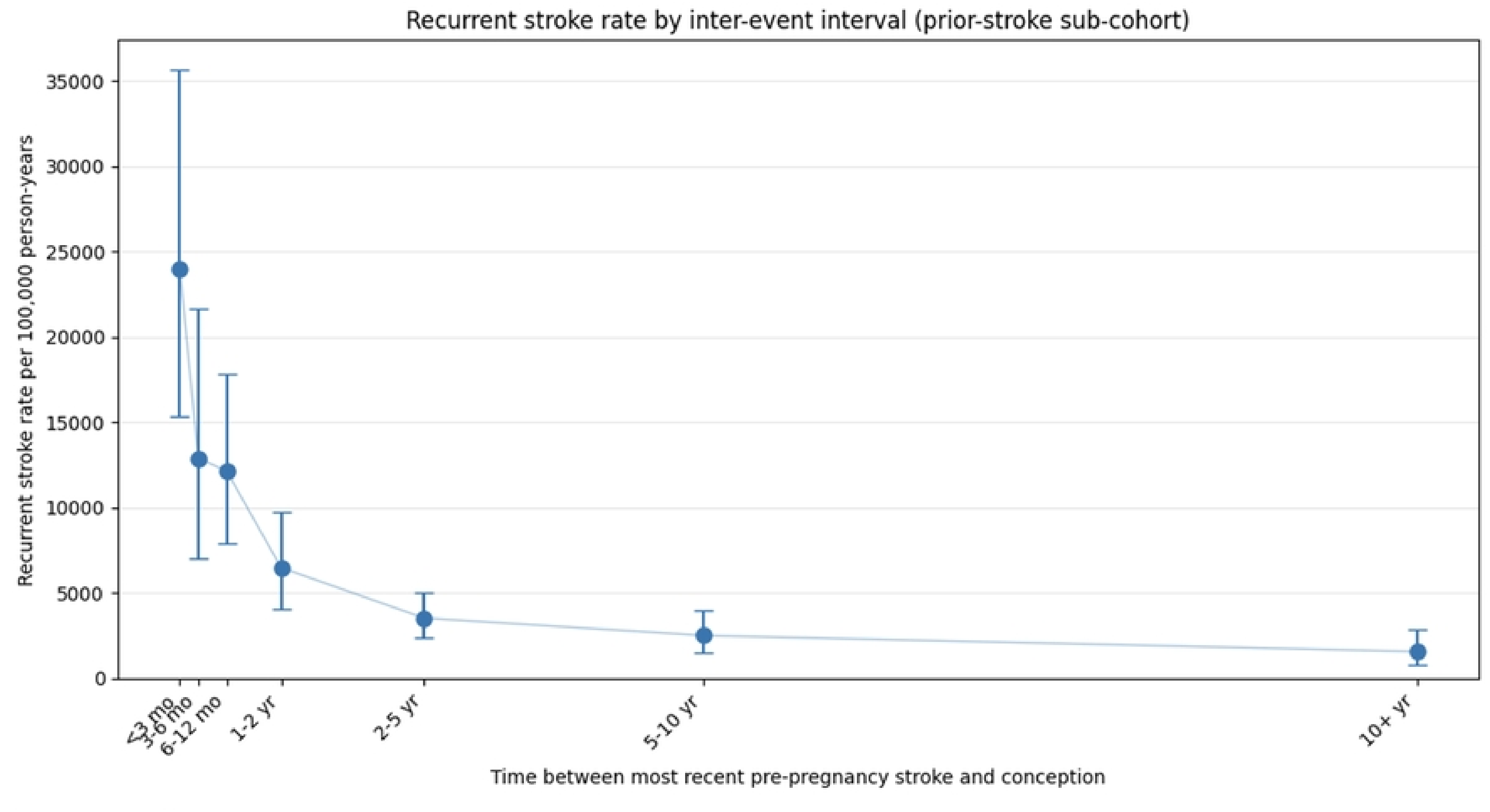
Incidence rates for stroke recurrence based on time from most recent pre-pregnancy stroke to conception. Recurrence was the first stroke in pregnancy or the year after delivery among women with prior stroke (n=1,935). Points show rates per 100,000 person-years with Poisson 95% CIs.

The relationship between time since previous stroke and recurrent stroke was robust to adjustment for relevant covariates (Supplemental Figure 3). Separation by stroke sub-types was underpowered for both the in-pregnancy and postpartum timeframes.

### Medications for Secondary Stroke Prevention in Pregnancy

Among the 1,935 women entering pregnancy with a history of stroke, 615 (32%) had been dispensed secondary-prevention medication in the preconception window, 29% of whom discontinued their medication in pregnancy (Supplemental Table 18, Supplemental Table 19).

In-pregnancy recurrence was more common among women who were dispensed secondary-prevention medication in the preconception period (aHR 1.53, 95% CI 1.19-1.97, p=0.001) (Supplemental Figure 4). Within the medicated group, there was no difference in stroke recurrence between those who stopped versus continued their medication in pregnancy (aHR 1.00, 95% CI 0.67-1.49, p=0.99) (Supplemental Figure 5).

### Cohort Validation and Sensitivity Analysis

Case-cohort sampling and inverse-probability weighting performed as intended, with good covariate balance after weighting (Supplemental Tables 20-23, Supplemental Figures 6-7). A sensitivity cohort including secondary care records without an overnight stay was curated, resulting in 315 more episodes and 295 more individuals. 180/315 (57%) of episodes that appeared in the sensitivity cohort were TIA, and only 20/315 (6%) were recurrences. Given that this cohort was curated to check for overestimation of stroke recurrence, these records remained out of the main analysis. Validation of stroke subtypes against SSNAP entries showed good agreement among the date-aligned episodes (99% for IS, 96% for ICH). Overall, 200/530 (38%) of pregnancy-related ICH or IS were date-matched to SSNAP records (Supplemental Table 24). Following inclusion of CVT (n=285), SDH (n=100), TIA (n=1,010), and single-day secondary care episodes (n=315), our analytic results were not materially different (Supplemental Tables 25-43, Supplemental Figures 8-19). 1 in 3,121 pregnant women in England experienced CVE during pregnancy, with a further 1 in 2,519 having a CVE in the year after birth (Supplemental Table 27). In total, 1 in 1,462 women experienced a CVE in pregnancy or post-birth.

## Discussion

This was a national, population-level cohort of over two million pregnancies in England during and after the COVID-19 pandemic. Stroke during pregnancy and the first year postpartum were rare but not negligible, affecting approximately 1 in 2,408 women. Risk was strongly concentrated around delivery, peaking in the third trimester and first twelve weeks postpartum. In-pregnancy COVID-19 diagnosis was not associated with stroke. Prior stroke conferred risk for pregnancy-related stroke, with recurrence risk driven principally by how recently a pre-pregnancy stroke had occurred. Among the pregnancy complications examined, hypertensive disorders of pregnancy (HDP) were the dominant stroke-associated exposure. Women with prior stroke history were more likely to be vaccinated against COVID-19 infection before pregnancy than women with no stroke history.

The finding that in-pregnancy COVID-19 diagnosis was not significantly associated with increased stroke risk is aligned with previous findings of thrombotic and cardiovascular events and COVID-19 in pregnancy.^8^ Women entering pregnancy with prior stroke were more likely than the general pregnant population to have been fully vaccinated against COVID-19 before conception, in line with guidelines prioritising higher-risk individuals for earlier vaccination.^12,13^ Following adjustment, there was no association between COVID-19 vaccination and in-pregnancy stroke.

The finding that time since index stroke was the strongest predictor of recurrent pregnancy-related stroke may provide valuable information for clinical guidance of women with stroke who are considering pregnancy. Incidence of recurrent pregnancy-related stroke fell steeply with increasing time from the most recent pre-pregnancy stroke to conception, from approximately 1 in 4 women per year of follow-up at <3 months to approximately 1 in 28 at 2-5 years and 1 in 63 at 10+ years. The exploratory analysis of medication exposure showing a greater stroke risk among women who were still dispensed their secondary-prevention medications during the preconception period is consistent with the notion that conception should be delayed following a stroke. For women of reproductive age, initiating conversations about pregnancy, pre-conception counselling, and contraception are therefore important aspects of acute care following stroke.

The observed stroke rate is broadly consistent with population-based estimates of maternal stroke.^19,20^ In both the main and sensitivity analyses, hypertensive disorders of pregnancy were predictors of pregnancy-related stroke/cerebrovascular events. In our analyses, gestational diabetes was not associated with an increased risk of stroke, and this may reflect that elevated stroke risk associated with GDM is mediated by progression to type 2 diabetes, which our 1-year postpartum period does not meaningfully encompass.^21,22^

Our finding that risk peaks in the third trimester and early postpartum period is aligned with prior work,^19,23^ and strengthens the case for recommending that maternal blood pressure is managed proactively during these timeframes.

### Strengths and Limitations

A key strength of this work is whole-population coverage of linked primary and secondary care and maternity records for England, enabling national-scale description of stroke occurrence and recurrence during pregnancy. The use of medication dispensing data mitigates against misclassification from unfilled prescriptions, although adherence cannot be inferred. The case-cohort design with appropriate weighting supports valid estimation despite the rarity of the outcome. Validation with SSNAP for the available stroke subtypes and timeframe affirmed the methodology of stroke episode identification. However, SSNAP was not used to overwrite any events as not all stroke subtypes and lookback periods for the study’s exposure were included in the SSNAP database, which commenced in 2012.^24^

Several limitations warrant consideration. As a retrospective study using EHR, the analysis is constrained by the accuracy and completeness of routine coding. Only pregnancies resulting in a recorded birth were captured, so early losses and terminations are not represented, which may lead to underestimation of true in-pregnancy risk. Stroke episodes may in some cases have been overestimated, since a readmission or primary care visit in a person with prior stroke history could be captured by a code used to define a recurrent event. Clinical coding did not allow for subtyping of stroke by aetiology, but instead anatomical classification. Data missingness for gestational age and birth weight impacted the sample sizes available for analysis of SGA. The rarity of the outcome limited power for subtype-specific analyses and for comparisons between individual drug classes in secondary prevention. Finally, residual confounding, particularly by indication in the vaccination and medication analyses, must be considered.

## Conclusions

In this national cohort, stroke in pregnancy and the postpartum period was rare but strongly concentrated in the third trimester and the first weeks after delivery. Risk was dominated by a history of prior stroke and hypertensive disorders of pregnancy but was not associated with COVID-19 in pregnancy. Women entering pregnancy with a prior stroke were more likely than the general pregnant population to have been fully vaccinated against COVID-19 before conception, consistent with their prioritisation for early vaccine access.

Because risk of recurrence decreases with time, acute post-stroke care for women of reproductive age should incorporate contraceptive counselling and discussing the potential benefits of delaying pregnancy, which places haemodynamic strain on the cardiovascular system. Additionally, given that stroke risk is concentrated in the third trimester and first twelve weeks postpartum, clinical monitoring and risk mitigation such as blood pressure optimisation may be beneficial during these timeframes. Together, these findings offer a quantitative foundation for refining preconception counselling and perinatal monitoring for women who experience stroke.

## Data Availability

The data used in this study are available in NHS England’s Secure Data Environment (SDE) service for England, but as restrictions apply they are not publicly available (https://digital.nhs.uk/services/secure-data-environment-service). The CVD-COVID-UK/COVID-IMPACT research programme, led by the BHF Data Science Centre (https://bhfdatasciencecentre.org/), received approval to access data in NHS England’s SDE service for England from the Advisory Group for Data (AGD) (https://digital.nhs.uk/about-nhs-digital/corporate-information-and-documents/advisory-group-for-data) - formerly the Independent Group Advising on the Release of Data (IGARD) - via an application made in the Data Access Request Service (DARS) Online system (ref. DARS-NIC-381078-Y9C5K) (https://digital.nhs.uk/services/data-access-request-service-dars/dars-products-and-services). The CVD-COVID-UK/COVID-IMPACT Approvals & Oversight Board (https://bhfdatasciencecentre.org/areas/cvd-covid-uk-covid-impact/) subsequently granted approval to this project (CCU018) to access the data within NHS England’s SDE service for England. The anonymised data used in this study were made available to accredited researchers only. Those wishing to gain access to the data should contact in the first instance. The code will be available at https://github.com/BHFDSC/CCU018_06.

## Acknowledgments

This work was carried out with the support of the BHF Data Science Centre led by Health Data Research UK (BHF Grant no. SP/19/3/34678). This study made use of anonymised data held in NHS England’s Secure Data Environment service for England, made available via the BHF Data Science Centre’s CVD-COVID-UK/COVID-IMPACT Consortium. This work used data provided by patients and collected by the NHS as part of their care and support. We would also like to acknowledge all data providers who make health relevant data available for research. The BHF Data Science Centre’s Health Data Science Team provided data curation resources and support.

## Contributors

Jasmine X Kiley: Conceptualization, Methodology, Software, Formal Analysis, Validation, Funding Acquisition, Investigation, Data Curation, Writing – Original Draft, Writing – Review & Editing, Visualization. Isabel Walter: Methodology, Software, Formal Analysis, Validation, Data Curation, Writing – Review & Editing. Alexia Sampri: Conceptualization, Methodology, Software, Formal Analysis, Validation, Data Curation, Writing – Review & Editing. Lars Murdock – Methodology, Software, Validation, Data Curation, Writing – Review & Editing. Manuel Martellini O Nocentini: Methodology, Writing – Review & Editing. Luigi Filippo Brizzi: Methodology, Validation, Data Curation, Writing – Review & Editing. Thomas Bolton: Methodology, Software, Data Curation, Writing – Review & Editing. John Nolan: Methodology, Software, Data Curation. Fionna Chalmers: Methodology, Software, Data Curation. Catriona Bhagra: Conceptualization, Methodology, Validation, Writing – Review & Editing. Jennifer E Jardine: Conceptualization, Methodology, Validation, Writing – Original Draft, Writing – Review & Editing. William Whiteley: Methodology, Validation, Writing – Review & Editing. Angela M Wood: Resources, Writing – Review & Editing, Supervision, Project Administration, Funding Acquisition. Elena Raffetti: Validation, Resources, Writing – Review & Editing, Supervision, Project Administration, Funding Acquisition. Catherine E Aiken: Conceptualization, Methodology, Writing – Original Draft, Writing – Review & Editing, Visualization, Supervision, Project Administration, Funding Acquisition. JXK, IW, AS, LM, MM, ER accessed and verified the underlying data supporting the manuscript.

## Data Sharing

The data used in this study are available in NHS England’s Secure Data Environment (SDE) service for England, but as restrictions apply they are not publicly available (https://digital.nhs.uk/services/secure-data-environment-service). The CVD-COVID-UK/COVID-IMPACT research programme, led by the BHF Data Science Centre (https://bhfdatasciencecentre.org/), received approval to access data in NHS England’s SDE service for England from the Advisory Group for Data (AGD) (https://digital.nhs.uk/about-nhs-digital/corporate-information-and-documents/advisory-group-for-data) - formerly the Independent Group Advising on the Release of Data (IGARD) - via an application made in the Data Access Request Service (DARS) Online system (ref. DARS-NIC-381078-Y9C5K) (https://digital.nhs.uk/services/data-access-request-service-dars/dars-products-and-services). The CVD-COVID-UK/COVID-IMPACT Approvals & Oversight Board (https://bhfdatasciencecentre.org/areas/cvd-covid-uk-covid-impact/) subsequently granted approval to this project (CCU018) to access the data within NHS England’s SDE service for England. The anonymised data used in this study were made available to accredited researchers only. Those wishing to gain access to the data should contact in the first instance.

## Declaration of AI Use

During the preparation of this work, the authors used Claude Opus 4.8, 5, 5.5 for writing and editing of code for this manuscript. The authors reviewed and edited the output as needed and take full responsibility for the content of the published article.

